# Standardized Imaging-guided Contact Selection for Deep Brain Stimulation in Parkinson Disease: A Randomized Crossover Trial

**DOI:** 10.64898/2026.12.05.26369730

**Authors:** Gregor A. Brandt, Lisa Piotrowsky, Jan Niklas Petry-Schmelzer, Christina van der Linden, Charlotte Schedlich-Teufer, Veerle Visser-Vandewalle, Gereon R. Fink, Till A. Dembek, Michael T. Barbe

## Abstract

**Importance:** Contact selection is a crucial programming step in subthalamic deep brain stimulation for Parkinson disease. Conventional monopolar review is demanding, time-consuming, operator-dependent, and acute stimulation effects may not fully represent long-term benefits. Imaging-guided selection has been proposed as a more efficient approach, but standardization and comparative evaluation of its therapeutic effects are pending.

**Objective:** To determine whether patients prefer a standardized imaging-guided contact selection protocol over conventional programming.

**Design, Setting, and Participants:** Randomized, double-blind, crossover trial (2 x 1 week) with a predefined interim analysis. At our single academic center (Cologne, Germany), we enrolled adults with Parkinson disease who had bilateral directional subthalamic deep brain stimulation for at least 10 weeks and were on stable medication. Of 31 individuals screened, 18 were enrolled and completed both periods.

**Interventions:** Standardized imaging-guided contact selection targeting the dorsolateral subthalamic nucleus and conventional contact selection based on clinical assessment of acute stimulation effects.

**Main Outcomes and Measures:** The prespecified primary outcome was patient preference. Secondary outcomes included motor symptom control (acute and after 1 week of continuous stimulation), motor fluctuations, freezing of gait, and stimulation thresholds.

**Results:** Among 18 participants, 14 (78%; 95% CI, 52% to 94%) preferred the imaging-guided protocol (Prescott test, P = .039), so the trial stopped at the predefined interim analysis. In secondary exploratory analyses, motor symptom control did not differ acutely, whereas imaging-guided programming yielded greater motor improvement after 1 week (MDS-UPDRS III MedOFF/StimON mean difference, -6.6 points; 95% CI, -9.7 to -3.4). Conventional contact selections were associated with wider therapeutic windows, which did not predict preference or chronic benefit.

**Conclusions and Relevance:** In this randomized crossover trial, 14 of 18 patients (78%) preferred contact selection based on a standardized imaging-guided protocol over conventional programming, meeting a predefined stopping criterion. Exploratory analyses suggested greater motor improvement after 1 week of continuous stimulation despite narrower therapeutic windows, whereas acute motor symptom control did not differ, challenging conventional programming strategies.

**Trial Registration:** Deutsches Register Klinischer Studien Identifier: DRKS00034229 (registered May 27, 2024); https://www.drks.de/DRKS00034229

**Key Points:** *Question:* Do people with Parkinson disease prefer deep brain stimulation programming based on standardized imaging-guided contact selection over conventional programming?

*Findings:* In this randomized, double-blind, crossover trial of 18 participants, 14 (78%) preferred imaging-guided over clinical contact selection, and the trial met its predefined stopping criterion at the interim analysis. In a secondary exploratory analysis, imaging-guided programming was also associated with greater motor improvement after 1 week of continuous stimulation.

*Meaning:* These findings suggest that standardized imaging-guided contact selection may improve patient-relevant outcomes in subthalamic deep brain stimulation for Parkinson disease beyond conventional approaches.

## Introduction

Subthalamic deep brain stimulation (DBS) is an established treatment for advanced Parkinson disease (PD), reducing motor fluctuations and improving quality of life^1–3^. With the advent of directional leads and multi-contact configurations, programming options have increased substantially, raising the potential for anatomically tailored stimulation but also increasing the complexity of contact selection^4–7^.

Conventional contact selection relies on trial-and-error testing of acute stimulation effects, in which a clinician typically tests each contact for therapeutic and side-effect thresholds and selects the contact with the widest therapeutic window^8,9^. This approach is time-consuming, depends on clinician experience, and burdens patients with repeated acute test stimulations while off medication^10,11^. Furthermore, the stabilization of symptom response can vary from seconds to days, so acute contact selection is driven predominantly by fast-responding signs and may not reflect steady-state benefit^12–15^. Initial settings regularly require adjustments during follow-up, and, to our knowledge, the interrater reliability of clinical contact selection has never been formally assessed^9,16^.

Converging evidence links optimal therapeutic response to stimulation in the dorsolateral region of the subthalamic nucleus, motivating contact selection based on anatomical information derived from visual assessment of individual imaging^17–22^. While prior studies consistently demonstrated reductions in programming time, clinical non-inferiority to conventional programming remains insufficiently established, as investigations largely relied on acute assessments or small cohorts, leaving clinical efficacy insufficiently characterized^10,11,23–25^. Importantly, imaging-guided programming has typically been described without an explicit, prespecified decision algorithm, limiting reproducibility and standardization^10,11,23,26^.

We therefore conducted a randomized, double-blind, crossover trial comparing a standardized, prespecified imaging-guided contact selection protocol against conventional clinical programming in participants with bilateral directional STN-DBS^27^. The primary outcome, patient preference after 1 week of treatment per arm, was chosen because it closely reflects real-world conditions and integrates efficacy, side effects, and tolerability into a single, patient-centered judgment.

## Methods

### Study Design and Oversight

The CONECT trial was a monocentric, randomized, double-blind, crossover trial (DRKS00034229, registered May 27, 2024) conducted at the Department of Neurology, University Hospital Cologne, Germany. The study protocol was written in accordance with SPIRIT 2013 guidelines^28^ and has been published.^27^ The trial protocol is available in Supplement 1. The primary analysis tested the null hypothesis of no preference against a 2-sided alternative using the Prescott test (eMethods in Supplement 2)^29^, with an interim analysis after the third of five planned randomization blocks (n = 18, 6 participants per block). Ethics approval was obtained from the Ethics Committee of the Medical Faculty, University of Cologne (reference 23-1367). All participants provided written informed consent. No external funding was received. CONSORT 2025 reporting guidelines^30^ were followed. Trial monitoring was conducted by the Clinical Trials Center Cologne (ZKS Köln). Source data verification included 100% of eligibility criteria and primary endpoint data, as well as >75% of all collected data.

### Participants

Participants were enrolled from July 2024 to May 2025. Eligible participants had a clinically confirmed PD diagnosis (MDS criteria^31^), bilateral directional STN-DBS implanted ≥10 weeks, high-resolution preoperative isometric MRI (T1- and T2-weighted, 3T, 1.0-mm^3^ voxel size) and postoperative CT (IQon Spectral CT, iCT 256, Brilliance 256, Philips Healthcare, The Netherlands) available from routine clinical imaging, and a stable dopaminergic medication regimen for ≥2 weeks. Exclusion criteria included debilitating postural instability, cognitive impairment meeting dementia criteria, vestibular or orthopedic comorbidities with significant functional impact, dopamine dysregulation syndrome, and inability or unwillingness to reliably operate the DBS patient remote.

### Randomization and Blinding

Block randomization (blocks of 6: 3×AB and 3×BA sequences) generated balanced treatment order assignment via sealed envelopes. One designated, unblinded programmer (L.P.) determined treatment order, established imaging-guided contact selection, and handled programming devices during blinded assessments of stimulation thresholds and definitive programming. All remaining team members, clinical assessors, and participants were blinded to allocation. Motor assessments were performed by video-based blinded rating. Unblinding was permitted in case of serious adverse events, which did not occur.

### Interventions

#### Intervention A (Experimental)

The study intervention consisted of a DBS program with imaging-guided contact selection. Preoperative T1- and T2-weighted MRI and postoperative CT, acquired as part of routine clinical care, were processed using Brainlab Elements GUIDE XT (Brainlab, Munich, Germany). To ensure a uniform pipeline, imaging of all participants was processed with the same software. The full processing methodology is described in the published protocol.^27^ Contacts were selected per a prespecified standardized protocol.^11^ The dorsal aspect of a modeled standard volume of tissue activated (VTA, 2 mA, 60 µs, 130 Hz) was aligned with the dorsal border of the STN segmentation, which was adjusted manually based on individual T2 contrast. If the lead was positioned within the visual center of the posterior third of the STN, omnidirectional stimulation was applied. Otherwise, the directional focus was oriented toward the posterodorsal STN.

#### Intervention B (Comparator)

The comparator was conventional contact selection based on clinical assessment of acute stimulation effects. An experienced DBS clinician (CST, CvdL, GAB) performed sequential test stimulations at each contact, assessing therapeutic efficacy and side effects, and selected the optimal contact based on clinical judgment.

Both programs used identical stimulation parameters for pulse width (60 μs) and frequency (130 Hz). The blinded DBS expert set initial amplitudes to the rigidity threshold + 0.5 mA, and participants were then encouraged to further titrate the stimulation amplitude using their handheld device during days 1–3 of each treatment week, followed by a stable observation period (days 4– 7). The pre-trial stimulation program was available as a rescue strategy throughout the whole study period.^32^

### Outcomes

The primary outcome was patient preference after exposure to both DBS configurations, assessed after the second treatment week using a standardized binary choice with the option to refrain from stating a preference. Both the primary outcome and analysis method were prespecified in the registered protocol.^27^

Secondary outcomes were motor symptoms (MDS-UPDRS^33^ III (MedOFF/StimON)) assessed acutely (>15 min after programming) and chronically (after one week of continuous use and autonomous amplitude titration (MedOFF/StimON)), as well as motor complications (MDS-UPDRS^33^ IV) and freezing of gait (FOG-Q^34^) after each treatment week; stimulation thresholds; and MDS-UPDRS I and II, PDQ-39, and MDS-NMSS at follow-up. Participants completed motor diaries on the first 3 days of the stable period of each treatment week. Accelerometry, a further prespecified secondary outcome, will be reported separately. Adverse events were recorded at each visit.

### Statistical Analysis

The primary analysis followed a modified intention-to-treat approach as prespecified, including all randomized participants who received at least one intervention and stated a preference.

The primary null hypothesis was that no preference would exist between the two DBS configurations (equal preference probability of 0.50). Patient preference was analyzed using the Prescott test for crossover trials with binary outcomes, which accounts for period-by-treatment interaction. A 2-sided significance level of α = .05 was applied. Effect size was quantified using Cohen’s h.

Sample size was estimated at n = 27 (Cohen’s h = 0.80 against no preference; power 80%, α = .05, 2-sided) and 30 participants were planned, anticipating 10% dropout. The planned interim analysis after completion of both treatment arms of 18 participants (>50% of planned sample and 3 randomization blocks) applied two stopping criteria: (i) significant preference by Prescott test (P < .05) or (ii) dropout rate exceeding 70%.

A sequence effect was assessed prior to primary analysis using Fisher’s exact test. Carryover effects were considered negligible a priori given the immediate offset of DBS effects.

Continuous secondary outcomes were analyzed as prespecified: normality of paired differences was assessed with the Shapiro-Wilk test, and normally distributed outcomes were compared with repeated-measures ANOVA (paired t-test for two conditions). For non-normally distributed outcomes, the paired counterparts of the prespecified Kruskal-Wallis test were used (Wilcoxon signed-rank test, Friedman test), because the Kruskal-Wallis test assumes independent samples.

In 6 of 108 MDS-UPDRS III assessments (6%), individual items were missing and imputed using the mode for the respective item across all participants at the corresponding time point, as prespecified. All other primary and secondary outcome data were complete.

All reported P values are 2-sided. Secondary outcomes were not adjusted for multiple comparisons and should be interpreted as exploratory. As prespecified, treatment effects were also estimated in linear mixed models with treatment, period, and sequence as fixed effects and participant as a random effect, and subgroup analyses were performed for disease type, age, disease duration, levodopa equivalent daily dose, and Montreal Cognitive Assessment score. Post hoc exploratory analyses comprised MDS-UPDRS III domain subscores, the proportion of participants with a clinically relevant difference in MDS-UPDRS III (3.25 points^35^), and a hemisphere-level analysis of spatial overlap between programs (eMethods in Supplement 2). Analyses were performed using MATLAB 2024B (MathWorks, Natick, MA, USA).

## Results

### Participants

Between July 9, 2024, and May 5, 2025, 31 individuals were screened; 18 were enrolled, randomized, and completed both treatment periods (Figure 1). Of the 13 participants not enrolled, 5 did not meet eligibility criteria, and 8 declined participation. All 18 enrolled participants completed both treatment weeks, stated a preference, and were included in the primary analysis. No participant was lost to follow-up.

**Figure 1.**
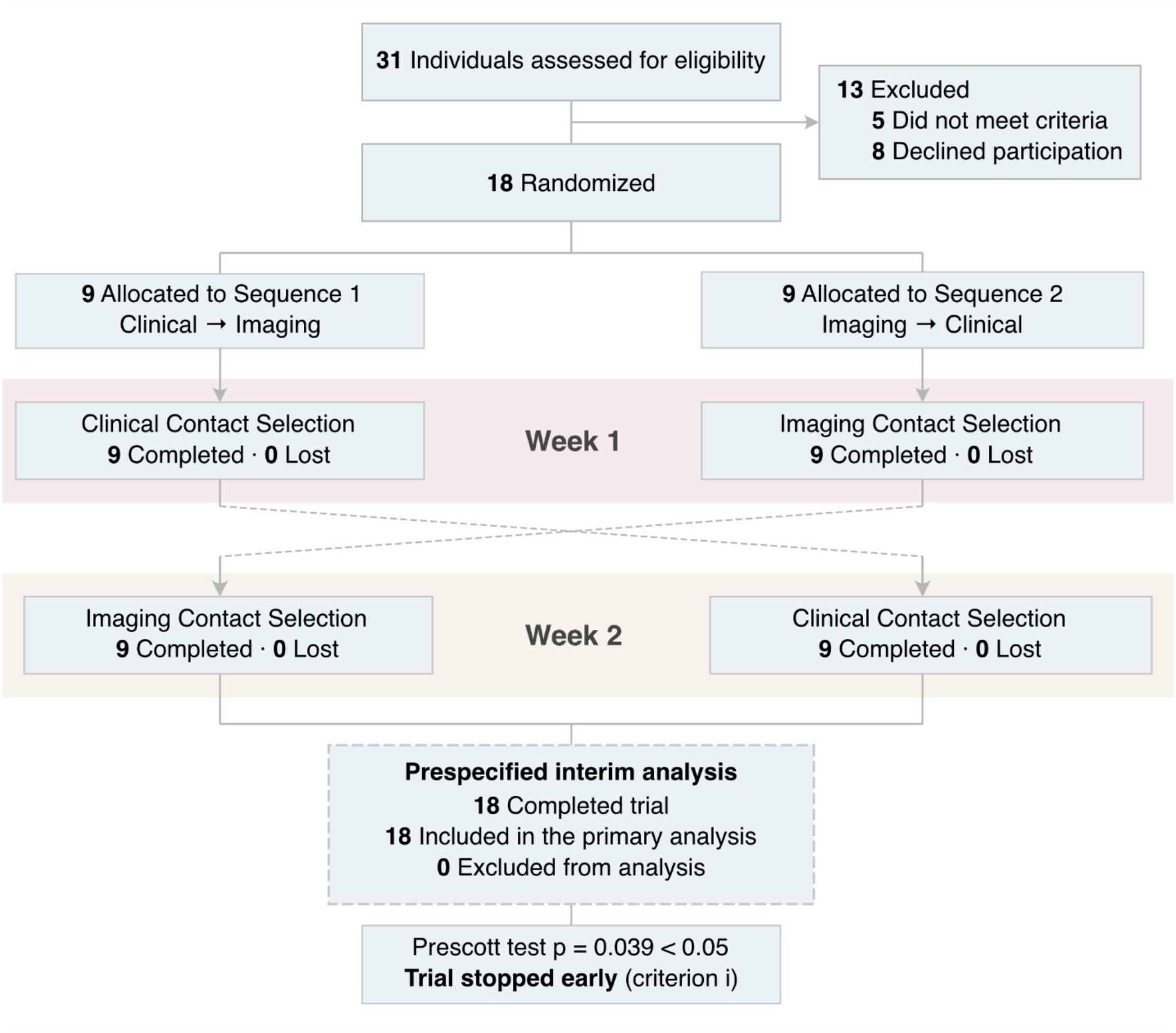
CONSORT 2025 Flow Diagram.

The trial was stopped early following the prespecified interim analysis, conducted on May 19, 2025. The Prescott test met stopping criterion (i) (P = .039), indicating a significant treatment preference. The principal investigator terminated enrollment in consultation with the Clinical Trials Center Cologne (ZKS Köln), as per protocol. No major protocol deviations had occurred. Baseline characteristics of the enrolled participants are shown in Table 1.

**Table 1:**
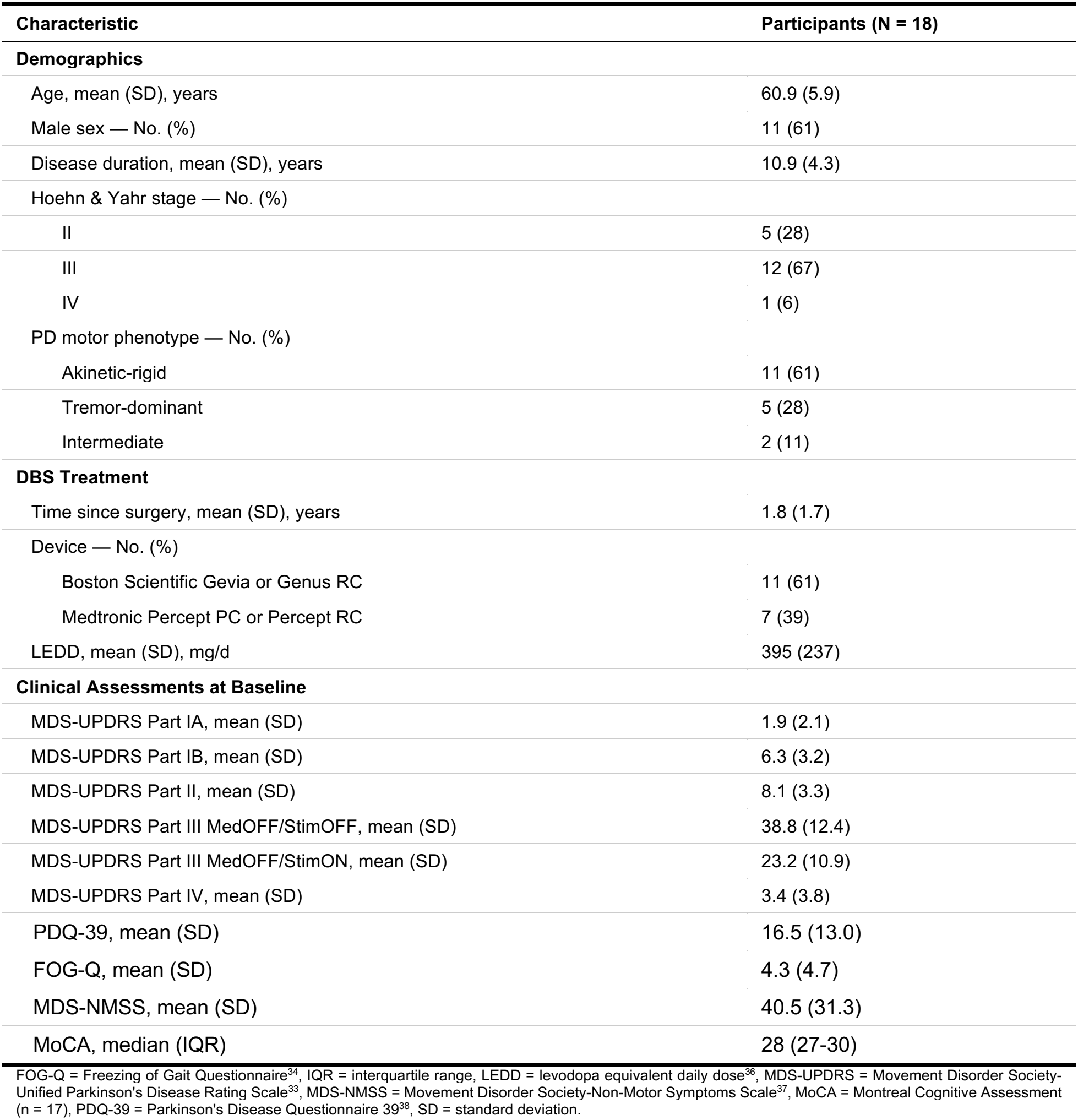
Baseline Characteristics of Participants.

| **Characteristic** | **Participants (N = 18)** |
|---|---|
| **Demographics** |  |
| Age, mean (SD), years | 60.9 (5.9) |
| Male sex — No. (%) | 11 (61) |
| Disease duration, mean (SD), years | 10.9 (4.3) |
| Hoehn & Yahr stage — No. (%) |  |
| II | 5 (28) |
| III | 12 (67) |
| IV | 1 (6) |
| PD motor phenotype — No. (%) |  |
| Akinetic-rigid | 11 (61) |
| Tremor-dominant | 5 (28) |
| Intermediate | 2 (11) |
| **DBS Treatment** |  |
| Time since surgery, mean (SD), years | 1.8 (1.7) |
| Device — No. (%) |  |
| Boston Scientific Gevia or Genus RC | 11 (61) |
| Medtronic Percept PC or Percept RC | 7 (39) |
| LEDD, mean (SD), mg/d | 395 (237) |
| **Clinical Assessments at Baseline** |  |
| MDS-UPDRS Part IA, mean (SD) | 1.9 (2.1) |
| MDS-UPDRS Part IB, mean (SD) | 6.3 (3.2) |
| MDS-UPDRS Part II, mean (SD) | 8.1 (3.3) |
| MDS-UPDRS Part III MedOFF/StimOFF, mean (SD) | 38.8 (12.4) |
| MDS-UPDRS Part III MedOFF/StimON, mean (SD) | 23.2 (10.9) |
| MDS-UPDRS Part IV, mean (SD) | 3.4 (3.8) |
| PDQ-39, mean (SD) | 16.5 (13.0) |
| FOG-Q, mean (SD) | 4.3 (4.7) |
| MDS-NMSS, mean (SD) | 40.5 (31.3) |
| MoCA, median (IQR) | 28 (27-30) |

FOG-Q = Freezing of Gait Questionnaire<sup>34</sup>, IQR = interquartile range, LEDD = levodopa equivalent daily dose<sup>36</sup>, MDS-UPDRS = Movement Disorder Society-Unified Parkinson's Disease Rating Scale<sup>33</sup>, MDS-NMSS = Movement Disorder Society-Non-Motor Symptoms Scale<sup>37</sup>, MoCA = Montreal Cognitive Assessment (n = 17), PDQ-39 = Parkinson's Disease Questionnaire 39<sup>38</sup>, SD = standard deviation.

### Primary Outcome

Of 18 participants, 14 (78%; 95% CI, 52% to 94%) preferred imaging-guided contact selection over clinical contact selection, while 4 (22%) preferred clinical contact selection. No participant abstained. At the planned interim analysis, the Prescott test demonstrated a statistically significant preference for imaging-guided contact selection (z = 2.06; P = .039; Cohen h = 0.59), meeting the predefined stopping criterion (i). There was no evidence of a sequence effect (Fisher exact test, P > .99).

### Secondary Outcomes

Secondary outcomes are reported in Table 2. After seven days of stimulation, the imaging-guided program resulted in significantly lower MDS-UPDRS III MedOFF/StimON scores compared to the clinical program (mean difference -6.6 (95% CI, -9.7 to -3.4); P < .001), whereas no difference was observed at the acute assessment (P = .26), indicating that the motor benefit emerged over time with ongoing stimulation and patient adjustments of the stimulation amplitude. The FOG-Q and MDS-UPDRS IV were also lower with imaging-guided stimulation (P < .001 and P = .02, respectively; eFigure 1A and B in Supplement 2), indicating favorable symptom control. Across stimulation conditions, MDS-UPDRS III differed significantly (repeated-measures ANOVA, P = .002). In Bonferroni-corrected post-hoc comparisons, only chronic clinical and chronic imaging-guided stimulation differed (P = .004). Motor diaries, evaluable in 16 participants, showed no significant difference between programs in the proportion of waking time spent ON without troublesome dyskinesia (imaging-guided vs clinical, mean 87% vs 77%; P = .21) or OFF (11% vs 21%; P = .40; eFigure 1D in Supplement 2). Estimates were unchanged in mixed models including period and sequence, with no period effects (eTable 1 in Supplement 2). Thirteen of 18 participants had a clinically relevant advantage in chronic MDS-UPDRS III with imaging-guided and 1 with clinical stimulation (Figure 2B). In exploratory analyses, the difference between programs increased from acute to chronic assessment (P = .03), driven by bradykinesia (P = .01), whereas rigidity and tremor did not differ at either time point (Figure 2D). Among MDS-UPDRS IV items, time in the OFF state, impact of fluctuations, and OFF dystonia were lower with imaging-guided stimulation (eFigure 1C). Exploratory subgroup analyses showed no significant effect modification (eFigure 1E and F).

**Figure 2.**
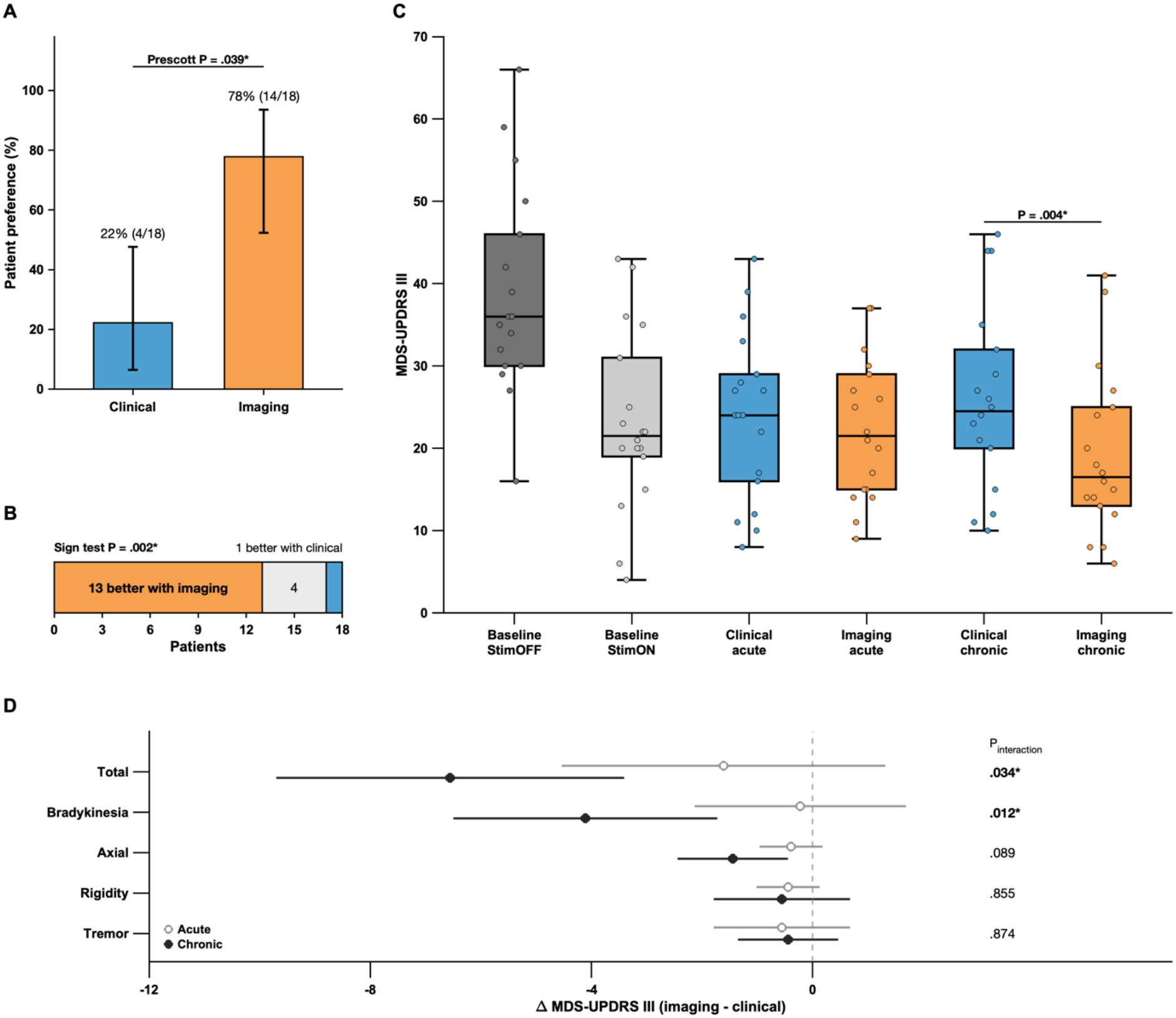
Patient Preference and Motor Outcomes. **A** Proportion of participants preferring each program (95% CI; Prescott test^29^). **B** Participants with a clinically relevant difference in MDS-UPDRS III between programs after 1 week (threshold 3.25 points^35^; sign test). C, MDS-UPDRS III (MedOFF) at baseline without stimulation (StimOFF) and with the pretrial program (StimON), and with each program at the acute and chronic assessment; P value Bonferroni-corrected for 10 comparisons among the 5 conditions with stimulation. **D** Mean difference (imaging - clinical) in MDS-UPDRS III total and domain subscores at the acute and chronic assessment (95% CI). Panels B and D are exploratory and not adjusted for multiplicity.

**Table 2:** Secondary Outcomes - Treatment Period Comparisons.

| **Outcome** | **Clinical** | **Imaging-guided** | **Mean Difference (95% CI)** | **P Value** |
|---|---|---|---|---|
| **MDS-UPDRS Part III, mean (SD)** |  |  |  |  |
| Baseline MedOFF/StimOFF | 38.8 (12.4) | — | — | — |
| Baseline MedOFF/StimON | 23.2 (10.9) | — | — | — |
| Acute MedOFF/StimON (15 min) | 23.9 (10.2) | 22.3 (8.6) | -1.6 (-4.5 to 1.3) | .26 |
| Chronic MedOFF/StimON (Day 7) | 25.8 (11.0) | 19.3 (10.0) | **-6.6 (-9.7 to -3.4)** | **<.001** |
| **MDS-UPDRS Part IV, mean (SD)** |  |  |  |  |
| Baseline | 3.4 (3.8) | — | — | — |
| Day 7 | 4.2 (3.9) | 2.3 (2.4) | **-1.9 (-3.4 to -0.4)** | **.02** |
| **FOG-Q, mean (SD)** |  |  |  |  |
| Baseline | 4.3 (4.7) | — | — | — |
| Day 7 | 4.8 (5.2) | 2.3 (4.3) | **-2.5 (-3.8 to -1.2)** | **<.001** |
| **Stimulation parameters, mean (SD)<br>mA per hemisphere** |  |  |  |  |
| Rigidity threshold | 1.5 (0.6) | 1.7 (0.6) | **0.2 (0.0 to 0.4)** | **.04** |
| Side-effect threshold | 4.2 (0.7) | 3.8 (0.6) | **-0.3 (-0.6 to -0.1)** | **.02** |
| Therapeutic window | 2.7 (0.9) | 2.2 (0.7) | **-0.5 (-0.8 to -0.2)** | **.003** |
| Final amplitude (Day 7) | 2.2 (0.7) | 2.2 (0.7) | 0.1 (-0.2 to 0.3) | .61 |
| **Contact configurations, n (%)** |  |  |  |  |
| Directional | 28 (78) | 35 (97) | — | **.04** |
| Multilevel | 9 (25) | 26 (72) | — | **<.001** |

CI = confidence interval, FOG-Q = Freezing of Gait Questionnaire<sup>34</sup>, MDS-UPDRS = Movement Disorder Society–Unified Parkinson's Disease Rating Scale<sup>33</sup>, SD = standard deviation. Two-sided P values are from paired t-tests or, for non-normally distributed differences (side-effect threshold, therapeutic window), Wilcoxon signed-rank tests; contact configurations were compared using exact McNemar tests. Negative differences indicate higher values with clinical contact selection. Analysis did not correct for multiple testing and should be considered exploratory.

In line with classic monopolar review methodology, stimulation thresholds revealed a wider therapeutic window for clinical contact selection (mean 2.68 mA vs 2.18 mA; mean difference - 0.50 (95% CI, -0.81 to -0.19); P = .003), driven by a lower rigidity suppression threshold and a higher side-effect threshold. Chronic stimulation amplitudes after participant titration did not differ between programs (mean 2.2 ± 0.7 mA vs 2.2 ± 0.7 mA, P = .61), indicating that superior motor outcomes with imaging-guided programming were not explained by higher stimulation intensity (eFigure 1G).

Comparing contact configurations between clinical and imaging-guided selections, imaging-guidance was associated with significantly more frequent multilevel configurations (clinical 25% vs imaging 72%, P < .001) and directional configurations (clinical 78% vs imaging 97%, P = .04). The average stimulation level (coded 1–4 from ventral to dorsal) was similar between programs (clinical 2.8 ± SD 0.5 vs imaging 2.7 ± 0.4), with no systematic shift toward dorsal or ventral stimulation across strategies (mean paired difference, −0.07 ± 0.68; 95% CI, −0.30 to 0.16; P = .54). The mean absolute difference in selected level was 0.46 ± 0.50, indicating that the two approaches often selected distinct contacts despite converging on the same average level. In an exploratory spatial analysis, imaging-guided stimulation was located more consistently in the posterodorsal subthalamic nucleus across participants (eFigure 2A in Supplement 2).

During a follow-up call approximately four weeks after the last study visit, 10 of 18 participants continued their preferred study program, 5 returned to pre-trial stimulation settings, and 3 chose the alternative study program. MDS-UPDRS IB scores were lower than at baseline (mean difference -1.7 (95% CI, -3.0 to -0.3), P = .02), while no significant changes were observed for other patient-reported outcomes or levodopa equivalent daily doses (eTable 2 in Supplement 2).

#### Adverse Events

No serious adverse events occurred during the trial. A total of 18 adverse events were recorded across 10 participants. All events resolved spontaneously or after stimulation adjustment (Table 3). No participant withdrew from the study due to an adverse event.

**Table 3:** Adverse Events.

| **Adverse Event, No. (%)** | **Clinical (n = 18)** | **Imaging-guided (n = 18)** |
|---|---|---|
| Motor symptoms |  |  |
| Severe dyskinesia | 1 (5.6) | 0 |
| Hand dystonia | 1 (5.6) | 1 (5.6) |
| Transient ptosis | 0 | 1 (5.6) |
| Fall | 0 | 1 (5.6) |
| Sensory symptoms |  |  |
| Headache | 1 (5.6) | 1 (5.6) |
| Vertigo | 0 | 1 (5.6) |
| Nausea | 1 (5.6) | 0 |
| Restless legs syndrome | 0 | 1 (5.6) |
| Pain in lower extremities | 1 (5.6) | 0 |
| Lumbago | 1 (5.6) | 1 (5.6) |
| Psychiatric symptoms |  |  |
| Confusion | 1 (5.6) | 0 |
| Irritability | 1 (5.6) | 1 (5.6) |
| Dysthymia | 0 | 1 (5.6) |
| Autonomic symptoms |  |  |
| Increased urinary urgency | 0 | 1 (5.6) |
| **Weeks with ≥ 1 adverse event** | 6 (33.3) | 6 (33.3) |

## Discussion

In this randomized double-blind crossover trial, a significant majority of participants with PD treated with STN-DBS preferred a standardized imaging-guided contact selection protocol over conventional clinical contact selection (14 of 18; P = .039), leading to early termination of the study at a planned interim analysis.

Unlike prior studies that reported primarily clinician-rated and often short-term motor scores and programming time, we used patient preference after seven days of stimulation as a holistic outcome parameter that integrates meaningful motor and non-motor aspects, including tolerability beyond itemized scales or questionnaires. The fully prespecified imaging processing and contact selection algorithm furthermore addresses a reproducibility gap in current practice and can be transferred to other centers^27^.

Our findings both confirm and extend the literature. The absence of a difference in acute comparisons is concordant with prior trials reporting non-inferior acute motor symptom control for imaging-guided programming^10,23^. Importantly, a significant advantage for the imaging-guided approach exceeding the established threshold for minimally clinically important difference emerged only after one week of continuous use (MDS-UPDRS III mean difference -6.6; P < .001)^35^. The prolonged evolution of stimulation effects beyond short test trials is a well-known but insufficiently characterized phenomenon that restricts the scope of clinical testing^13,14^. In exploratory analyses, this delayed advantage arose in bradykinesia, whereas rigidity, the sign on which clinical contact selection is typically based, did not differ at either time point. Our observations highlight the limitations of acute assessments and might explain how imaging guidance can be leveraged to resolve cases with unsatisfactory symptom control after clinical programming^26^.

Notably, therapeutic windows were reassessed with blinded ratings and confirmed to be wider for the clinical contact selections, yet participants preferred the imaging-guided stimulation, experienced greater motor benefit, and reported fewer motor fluctuations and freezing of gait. These findings decouple the therapeutic window, the traditional optimization target of clinical testing, from patient-relevant outcomes and support the notion that maximizing the therapeutic window does not necessarily maximize clinical benefit, with important implications for established clinical routines.

Analysis of the selected contact configurations and the spatial distribution of stimulation fields offers a possible explanation for these findings. Imaging-guided selections more often combined several contacts and used directional stimulation, and the resulting stimulation was located more consistently in the motor part of the subthalamic nucleus, although both approaches stimulated at the same average level. In a hypothesis-generating post hoc analysis, the advantage of imaging-guided programming was larger when the clinical selection agreed less with the imaging-guided selection (eFigure 2 in Supplement 2).

This trial has important limitations. The trial stopped at a prespecified interim analysis, which carries two related caveats. First, the prespecified interim analysis was evaluated against a nominal 2-sided α of .05 rather than a group-sequential boundary with formal alpha-spending and stopping at the boundary tends to overestimate effect sizes. Accordingly, the primary result should be interpreted primarily through the proportions and confidence interval (14 of 18 participants, 78% (95% CI, 52%-94%)) preferring imaging-guided selection, rather than the P value alone. Reassuringly, the preference finding was internally consistent with the prespecified secondary outcomes, which moved in the same direction independently. We observed greater chronic motor improvement, fewer motor complications, and less gait disturbance. Still, the reduced sample size limits precision, and the point estimates reported here warrant confirmation in an adequately powered multicenter trial. Furthermore, treatments were each limited to 1 week, leaving longer-term durability and adverse event accrual untested. Finally, generalizability is limited to centers with routine access to high-resolution imaging and the required visualization software. Exploratory analyses were post hoc, not adjusted for multiplicity, and partly based on hemispheres, which are not independent within participants. Blinding integrity was not formally assessed.

## Conclusions

In this randomized crossover trial, people with PD and subthalamic deep brain stimulation preferred imaging-guided over conventional clinically guided contact selection, and exploratory analyses indicate greater motor improvement after 1 week of continuous stimulation despite narrower therapeutic windows during acute assessments. These findings imply that imaging-guided contact selection may improve patient-relevant outcomes and that the therapeutic window may not be the optimal target for contact selection, warranting multicenter validation.

## Supporting information

Supplement_1_protocol

## Data Availability

Trial data will be provided in anonymized form upon reasonable request.

## Acknowledgments

We acknowledge the patients and their families for their participation and commitment to this research. We thank study nurses Max Pohl and Justus Rewolle, and Parkinson nurse Susanne Hoffmann for their invaluable contributions to patient care and data collection. We thank M. Wicharz of the Clinical Trials Center (ZKS Köln) for careful trial monitoring and source data verification.

Claude (Anthropic) was used in November and December 2026 to assist with exploratory statistical analyses, MATLAB scripts for analyses and figures, and drafting and editing parts of the manuscript and supplement. All output was reviewed and verified by the authors, who take full responsibility for the content.

## Author Contributions

Drs Brandt and Barbe had full access to all of the data in the study and take responsibility for the integrity of the data and the accuracy of the data analysis. Dr Brandt and Ms Piotrowsky contributed equally as co–first authors.

Concept and design: Brandt, Piotrowsky, Petry-Schmelzer, Dembek, Barbe.

Acquisition, analysis, or interpretation of data: All authors.

Drafting of the manuscript: Brandt.

Critical review of the manuscript for important intellectual content: All authors.

Statistical analysis: Brandt.

Obtained funding: Piotrowsky.

Administrative, technical, or material support: Visser-Vandewalle, Fink, Barbe.

Supervision: Visser-Vandewalle, Barbe.

