## Supplement_1_protocol for "Standardized Imaging-guided Contact Selection for Deep Brain Stimulation in Parkinson Disease: A Randomized Crossover Trial"

#### Contents


1. Summary of protocol versions and amendments
2. Trial protocol, version 1.2, revised (April 2, 2025): English translation of the German original (CONECT Prüfplan)
3. Statistical analysis plan


The trial protocol was written in German. This document contains an English translation of the final approved version and a summary of all preceding versions. The translation follows the wording and structure of the original.

### 1. Summary of Protocol Versions and Amendments

| Version | Date | Changes | Ethics committee (reference 23-1367) |
| --- | --- | --- | --- |
| 1.0 | September 20, 2023 | Original protocol. | Favorable opinion subject to conditions, February 6, 2024 (meeting of January 18, 2024). Conditions included a justification of the sample size and a more detailed description of the statistical analysis. |
| 1.1 | March 4, 2024 | Section 3.1 (sample size calculation) added: primary end point patient preference with the option of indifference, analysis with the Prescott test, Monte Carlo simulation, 27 participants required, 30 planned.<br>Inclusion criterion reworded (Parkinson disease instead of idiopathic Parkinson syndrome).<br>Amplitude titration at visit A specified for both newly created programs.<br>Editorial corrections. | Conditions fulfilled; approval confirmed April 24, 2024. |
| 1.2 | January 30, 2025 | Montreal Cognitive Assessment added to the assessments at visit A. | Amendment received January 30, 2025; favorable opinion February 10, 2025. |
| 1.2, revised | April 2, 2025 | Section 3.1 revised: power simulation extended and Interim analysis added: after completion of more than 50% of the randomization blocks ($n = 18$), analysis of the discontinuation rate and of the primary end point; termination of the trial before the planned sample size ($n = 30$) if more than 70% of one treatment modality were discontinued or if the primary end point (Prescott test, $P < .05$) indicated a relevant treatment effect. No outcome data had been unblinded or analyzed at that time. | Amendment received April 2, 2025; favorable opinion April 8, 2025. |

Enrollment took place from July 9, 2024, to May 5, 2025. The interim analysis was performed on May 19, 2025.

### 2. Trial Protocol (CONECT Prüfplan), Version 1.2, Revised, April 2, 2025

#### 1. SCIENTIFIC OBJECTIVE

Parkinson disease is the second most common neurodegenerative disease and is defined by its cardinal motor symptoms (rigidity, tremor, and bradykinesia). While good symptom control can often be achieved with dopaminergic medication at the beginning of this chronic progressive disease, unpredictable fluctuations of symptoms frequently occur in later stages, leading to significant disability and a relevant deterioration of the quality of life of those affected.

Continuous high-frequency stimulation of the subthalamic nucleus (STN) is a well-established, highly effective therapy that can markedly reduce motor fluctuations in people with advanced Parkinson disease and leads to a reduced need for medication.

Nevertheless, the individual treatment result is highly variable and is determined above all by the precise positioning of the electric field.[1–3] To optimize precision, the therapeutic current can be delivered through different contacts at the tip of the electrode after stereotactic implantation. The selection of the therapeutically used contacts is an essential part of postoperative care and has so far been based on a structured examination, the so-called monopolar review, in which every single contact is activated on a trial basis and patients are then examined for therapeutic effects and unwanted side effects.

Particularly since the number of contacts on routinely used electrodes has doubled, this is a lengthy examination that is very strenuous for patients, can take several hours, and requires that the maximal motor symptom burden be provoked by a medication pause. Because of the subjective target parameters, the clinical judgment of the examiner, and the momentary condition of the person examined, some uncertainty often remains regarding contact selection. In clinical practice, contact selection frequently has to be adjusted again over time. Optimal treatment results are in part achieved only several months after implantation of the stimulation system.[4]

Group analyses have shown that stimulation in the dorsolateral or posterolateral STN achieves the most effective suppression of motor symptoms.[5–7] It is unclear whether this region, the so-called sweet spot, comprises exclusively parts of the nucleus or also the surrounding white matter.[8] To date, there are no prospective studies with therapeutic intervention on this question.

Three smaller studies have shown that, with the help of software already approved for clinical use (Brainlab Elements GUIDE XT), contact selection can be made by visualization of the individual anatomy on the basis of preoperative and postoperative imaging, which, compared with the conventional method, leads to comparable symptom control at least in the short term despite a markedly reduced time requirement.[9,10] A larger randomized controlled trial used a specially developed mobile application (MAP-DBS) and likewise showed comparable motor symptom control with less time required.[11] However, the specific procedure based on the individual visualization was in each case not defined or only vaguely defined and was ultimately left in detail to the expertise of the study physicians. Evidence-based therapeutic recommendations cannot be derived so far, in particular because of the vaguely defined methodology.

The scientific objective of this work is to evaluate, by prospective intervention, a clearly defined anatomy-based strategy for contact selection in subthalamic deep brain stimulation and to compare its therapeutic effectiveness with the conventional approach.

The primary end point of this double-blind, randomized crossover study is the patient preference between a clinically established and an anatomically informed therapy program. It is possible that smaller differences in effectiveness that are nevertheless relevant to everyday life will not be sufficiently captured by the usual motor rating scales (especially the Unified Parkinson’s Disease Rating Scale [UPDRS]). Patient preference appears to us to be a meaningful and sensitive surrogate for therapy-related changes in general quality of life, which we regard as the ultimate goal of treatment. As secondary parameters, motor symptoms will be quantified by standardized clinical examination, continuous accelerometry, and subjective symptom diaries, and the extent of fluctuations and gait disturbances as well as the burden of nonmotor symptoms will be quantified by established questionnaires.

### 2. STUDY PLAN

This is a monocentric, prospective study with a randomized, double-blind crossover design. After a formal screening examination, the study period extends over 14 days with 3 examination days. One month after the end of the intervention phase, a telephone follow-up of the patients takes place.

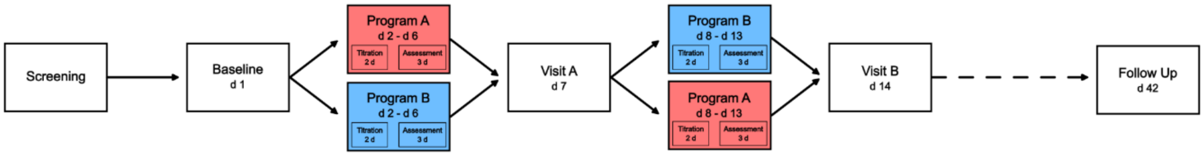


**Figure 1. Schematic Representation of the Study Course**

#### *2.1. Screening*

As part of the screening examination, the study physicians check the following inclusion and exclusion criteria:

##### *2.1.1. Inclusion criteria*

- Clinically established diagnosis of Parkinson disease
- Bilateral implantation of directional electrodes for deep brain stimulation in the subthalamic nucleus at least 10 weeks before the start of the study (models: Boston Scientific Vercise Cartesia or Medtronic SenSight)
- Unchanged Parkinson-specific medication for at least 2 weeks before the start of the study
- Age > 18 years

##### *2.1.2. Exclusion criteria*

- Insufficient image quality of the perioperative clinical imaging (cranial MRI/CT) for reconstruction of the individual electrode position
- Disabling postural instability
- Cognitive deficit relevant to everyday life
- Vestibular or orthopedic comorbidity relevant to everyday life
- Levodopa dysregulation syndrome
- Inability or unwillingness of the patient to use the patient remote control for independent adjustment of the stimulation amplitude

##### *2.1.3. Information and informed consent*

Study participants are informed about the planned study both in writing and orally (see patient information). Nonparticipation does not result in any disadvantage for the persons concerned.

#### *2.2. Visit A (day 1)*

##### *2.2.1. Clinical data*

The following patient data are recorded at visit A:

- Age
- Sex
- Disease type (akinetic-rigid, tremor-dominant, intermediate)
- Year of diagnosis of Parkinson disease
- Year of the first motor symptoms of Parkinson disease
- Month and year of implantation of the neurostimulation system
- Type of implanted electrodes and pulse generator
- Current Parkinson medication

– Hoehn and Yahr stage (in the unmedicated state)
– Stimulation parameters at the start of the study

##### ***2.2.2. Examinations and creation of the therapy programs***

The clinical examination and the creation of the therapy programs take place after a sufficiently long medication pause (usually overnight), because effects of deep brain stimulation could otherwise be distorted by an effect of medication on motor symptoms. This procedure corresponds to established clinical practice and is part of a usual monopolar review. The motor symptom burden is quantified in each case by a standardized physical examination (part III of the Movement Disorder Society–Unified Parkinson’s Disease Rating Scale [MDS-UPDRS]), which is video-documented to allow later blinded rating. If a patient does not feel able to come to the clinic during a medication pause, a home visit can take place. To allow blinding with regard to the stimulation programs, the examination is carried out by 2 examiners (examiner 1 and examiner 2).

After welcoming the patient, a clinical examination is first performed under the previous deep brain stimulation settings (MDS-UPDRS III MED OFF/STIM ON). After a 15-minute stimulation pause, the examination is repeated (MDS-UPDRS III MED OFF/STIM OFF). Subsequently, examiner 1 performs a clinical contact selection based on the assessment of the acute effect of test stimulations with 2 mA, 60 µs, 130 Hz each. In accordance with previous clinical practice, the specific procedure is left to the expertise of the examiner.

In parallel, examiner 2 performs the anatomically informed contact selection using the respective certified visualization software (Boston Scientific systems: GUIDE XT; Medtronic systems: SureTune 4) according to the following strategy:

A stimulation with 2 mA, 60 µs, and 130 Hz is visualized. The upper border of the visualized stimulation volume should be flush with the dorsal border of the subthalamic nucleus. If the electrode lies in the center of the posterolateral third of the subthalamic nucleus, an omnidirectional contact selection is chosen. Otherwise, the stimulation volume is oriented toward the posterolateral third by directional contact selection. If a directional contact selection is indicated but, because of the electrode position, no directional contact is available near the dorsal border of the subthalamic nucleus, the examiner can include the adjacent directional contacts in the contact selection to allow a directional orientation of the stimulation field.

Examiner 2 then stores 3 stimulation programs on the pulse generator:

– A) Clinical contact selection
– B) Anatomically informed contact selection
– C) Previous stimulation program as a reserve option

The order of A and B is randomized by examiner 2 via block randomization in cohorts of 5, so that examiner 1 and the study participants are blinded in this respect.

This is followed by a joint examination for amplitude titration of both newly created programs, in which examiner 1 performs the assessment and examiner 2 the programming steps, so that examiner 1 remains blinded with regard to contact selection. By successively increasing the stimulation amplitude at 60 µs and 130 Hz in steps of 0.5 mA, the thresholds for clinically effective stimulation (rigidity threshold) and for the occurrence of side effects are determined. The thresholds and the type of side effect are documented. On the basis of the respective rigidity threshold, an initial stimulation amplitude (rigidity threshold + 0.5 mA) is set for both stimulation programs. The upper limits for amplitude adjustment via the patient remote control are determined on the basis of the side-effect threshold.

For the created stimulation programs (A and B), a further standardized, video-documented examination is performed after a 15-minute wash-in phase each (MDS-UPDRS III MED OFF/STIM acute 1 and 2).

After completion of these examinations, 2 accelerometers (wristwatches) are put on and the Parkinson medication is resumed according to the medication plan.

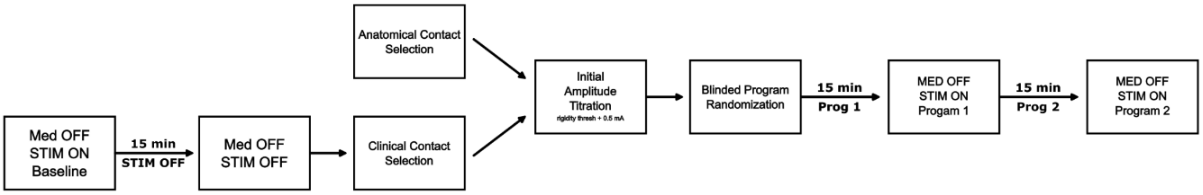


**Figure 2. Schematic Representation of the Programming and Examination Sequence on Day 1**

##### *2.2.3. Questionnaires*

Finally, the following clinical questionnaires are completed and recorded:

- Movement Disorder Society–Unified Parkinson’s Disease Rating Scale (MDS-UPDRS) parts I, II, and IV[12]
- Freezing of Gait Questionnaire (FOG-Q)[13]
- 39-item Parkinson’s Disease Questionnaire (PDQ-39)[14]
- Movement Disorder Society–Non-Motor Symptoms Scale (MDS-NMSS)[15]

##### *2.2.4. Final discussion*

After completion of the above examinations, a final discussion takes place in which the course of the study and in particular the instructions for the treatment weeks are repeated. The following topics are discussed:

- Recapitulation of the handling of the patient remote control
- Meaning of stimulation programs 1 to 3
- Explanation of the titration phase from day 1 to day 3
- Adjustments of the stimulation amplitude should be made in steps of no more than 0.2 mA and at intervals of 30 to 60 minutes each.
  - In the case of persistent bradykinesia, the stimulation amplitude for the corresponding side of the body should be increased.
  - If side effects occur when the stimulation amplitude is increased, the stimulation amplitude should be reduced again until the side effects subside.
  - If troublesome hyperkinesia occurs during the day after the stimulation amplitude has been increased, the stimulation amplitude should be reduced again.
- From day 4 and day 10, respectively, the stimulation amplitude should no longer be changed and a symptom diary should be kept in which the participant’s own assessment of mobility over the course of the day is documented.
- Written information material and a telephone number for short-notice consultation are provided (see information sheet).

##### *2.2.5. Tabular summary of visit A*

| | Time, min | Procedure |
|---|---|---|
| 1 | 10 | Welcome |
| 2 | 5 | Examination (MDS-UPDRS III MED OFF/STIM ON) |
| 3 | 15 | Stimulation pause and recording of clinical data |
| 4 | 5 | Examination (MDS-UPDRS III MED OFF/STIM OFF) |
| 5 | 60-90 | Clinical contact selection |
| 6 | 5 | Randomization |
| 7 | 15 | Amplitude titration |

| | **Time, min** | **Procedure** |
| --- | --- | --- |
| 8 | 15 | Stimulation program 1 |
| 9 | 5 | Examination (MDS-UPDRS III MED OFF/STIM 1) |
| 10 | 15 | Stimulation program 2 |
| 11 | 5 | Examination (MDS-UPDRS III MED OFF/STIM 2) |
| 12 | 30 | Questionnaires |
| 13 | 15 | Final discussion |
| Total | approx. 190-260 | |

#### *2.3. Treatment week 1 (day 1 to 6)*

Between day 1 and day 6, stimulation program 1 is used in everyday life. Each treatment week is divided into a titration phase of two and a half days and an evaluation phase. Continuous accelerometry is performed during the treatment week.

##### *2.3.1. Titration phase (day 1 to 3)*

After completion of the examinations on day 1, the titration phase begins. In the final discussion, study participants are instructed to readjust the stimulation amplitudes using their remote control. Corresponding instructions are provided in written form (see information sheet).

##### *2.3.2. Structured telephone call (day 4)*

On the morning of day 4, a structured telephone call takes place in which the following topics are discussed and, if applicable, concerns of the study participants are addressed:

- Final stimulation amplitudes after the titration phase
- Notes on the end of the titration phase and renewed explanation of the symptom diary
- Offer to discuss concerns

##### *2.3.3. Evaluation phase (day 4 to 6)*

During the evaluation phase from day 4 to day 6, the stimulation amplitudes should no longer be changed. Study participants are asked to keep an hourly symptom diary.

#### *2.4. Visit B (day 7)*

On the morning of day 7, a clinical examination is performed after an overnight medication pause (MDS-UPDRS III MED OFF/STIM chronic 1). If individual study participants do not feel able to come to the clinic during a medication pause, a home visit can take place or the medication pause can be waived. The medication is then continued according to the medication plan.

After completion of the physical examination, the stimulation program is changed and stimulation program 2 is activated. Two symptom questionnaires (MDS-UPDRS part IV and NFOG-Q) are completed with reference to the preceding treatment week.

The instructions for the coming treatment week are recapitulated in analogy to treatment week 1 (see 2.2.4). In addition, the accelerometers are exchanged and the accelerometry data of the preceding week are saved.

#### *2.5. Treatment week 2 (day 7 to 13)*

Between day 7 and day 13, stimulation program 2 is tested in everyday life. In analogy to treatment week 1, the treatment week is divided into a titration phase of two and a half days and an evaluation phase.

##### *2.5.1. Titration phase (day 7 to 9)*

The titration phase from day 7 to day 9 is carried out in analogy to treatment week 1 (see 2.3.1).

##### ***2.5.2. Structured telephone call (day 10)***

The structured telephone call is carried out in analogy to treatment week 1 (see 2.3.2).

##### ***2.5.3. Evaluation phase (day 10 to 13)***

The evaluation phase from day 10 to day 13 is carried out in analogy to treatment week 1 (see 2.3.3).

#### ***2.6. Visit C (day 14)***

On the morning of day 14, a clinical examination is performed after an overnight medication pause (MDS-UPDRS III MED OFF/STIM chronic 1). If individual study participants do not feel able to come to the clinic during a medication pause, a home visit can take place or the medication pause can be waived. The medication is then continued according to the medication plan.

##### ***2.6.1. Final discussion***

After completion of visit C, the intervention phase ends. Study participants are asked about their preference, that is, whether they currently prefer stimulation program 1 or stimulation program 2. The study programs created remain on the neuromodulation system, so that study participants continue to have the option of switching between the programs afterward.

#### ***2.7. Telephone follow-up (day 42)***

In a structured telephone follow-up on day 42, the following information and data are recorded:

- Current stimulation program
- Stimulation amplitudes
- Current medication plan
- MDS-UPDRS parts I, II, and IV
- PDQ-39
- FOG-Q
- MDS-NMSS

#### ***2.8. Special cases***

If patients experience an intolerable worsening of Parkinson symptoms during the first treatment week that cannot be improved by adjusting the stimulation amplitudes, the treatment week can be discontinued by the study participants at any time, and visit B and the subsequent treatment week 2 can be brought forward. The same applies to the second treatment week, which can also be discontinued, so that visit C and the end of the intervention phase can be brought forward. Even in the case of a shortened intervention phase, the primary end point (patient preference) is recorded and evaluated.

#### **3.1. SAMPLE SIZE CALCULATION**

The binary measure of patient preference with regard to the stimulation programs used, with the option of indifference, is chosen as the primary end point. The Prescott test of equality (Prescott, 1981)[12] is used for the analysis; it is particularly suitable for the binary crossover design, is robust against order effects, and allows indifference as a result.[13] A so-called wash-over effect, which would impair the validity of the test, is not to be assumed with the chosen study design and form of therapy, because stimulation effects subside within a few hours.

Because, to our knowledge, no established method is available for estimating statistical power as a function of sample size for this test, a Monte Carlo simulation was performed (100 000 iterations of 4 different tests for binary end points based on pseudorandomized outcome constellations) for sample sizes from 10 to 100. With reference to the normalized treatment effect (Cohen h), the simulations were carried out for a small (measurable but insignificant; $h = 0.2$), medium (moderate but perceptible; $h = 0.5$), and large (substantial, clinically relevant; $h = 0.8$) treatment effect (Figure 3). To improve statistical discrimination, the end point is assessed without the option of indifference.

The simulations showed that a sample size of 27 and 63, respectively, is necessary so that the null hypothesis (“There is no large or medium difference, respectively, between the therapy procedures applied”) can be accepted with a statistical power > 80%. P values < .05 indicate, with a probability > 95%, a significant difference in therapy preference. The measured distribution of preference allows extrapolation of a treatment effect (Cohen h).

Because this is the first investigation of the standardized therapy procedure, the presence or absence of a large treatment effect is examined in this study, so that a sample size of 27 must be required before the null hypothesis is accepted. Assuming a dropout rate of 10%, a sample size of 30 therefore results in a statistical power of 80% to detect a large treatment effect.

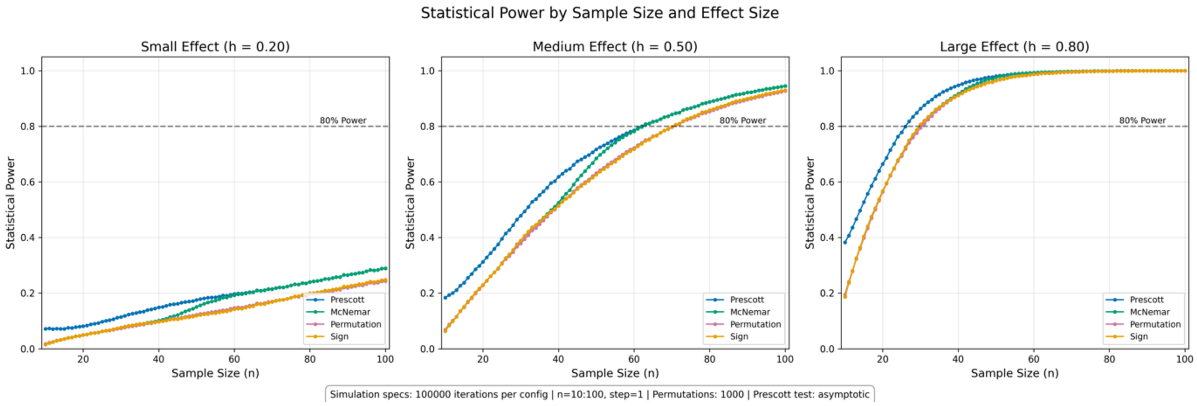


**Figure 3. Monte Carlo Simulations (100 000 Iterations) for 4 Tests for Binary End Points (Prescott Test, Blue; McNemar Test, Green; Permutation Statistics [1000 Permutations], Red; Sign Test, Yellow): Power for Different Treatment Effects (Small, Medium, Large) for n = 10 to 100**

Because the treatment effect cannot be extrapolated so far, an interim analysis is planned for safety reasons. When more than 50% of the randomization blocks (n = 18) have been completed, the discontinuation rate of the treatment weeks and the primary end point are analyzed provisionally. If more than 70% of one treatment modality have been discontinued, or if the primary end point (Prescott test of equality, P < .05) already indicates a relevant treatment effect, the study is terminated before the planned sample size (n = 30) is reached.

### 3. Statistical Analysis Plan

The statistical analysis of the primary end point, the sample size calculation, and the interim analysis are specified in section 3.1 of the trial protocol. The analysis of the secondary end points, the handling of missing data, and the additional analyses (subgroup analyses and mixed models) were specified in the published study protocol, which was submitted on April 27, 2025, before the interim analysis:

Brandt GA, Piotrowsky L, Petry-Schmelzer JN, et al. Comparative evaluation of standardized imaging-guided contact selection for subthalamic deep brain stimulation in Parkinson’s disease: study protocol for a randomized double-blind crossover trial. Trials. 2026;27:89. doi:10.1186/s13063-025-09396-3

No separate statistical analysis plan was written.
