## Supplement_2_data for "Standardized Imaging-guided Contact Selection for Deep Brain Stimulation in Parkinson Disease: A Randomized Crossover Trial"



- **eMethods. Additional Statistical Methods**
- **eTable 1. Mixed Models Including Period and Sequence**
- **eTable 2. Secondary Outcomes at Follow-up**
- **eFigure 1. Secondary Outcomes, Motor Diaries, Subgroup Analyses, and Stimulation Amplitudes**
- **eFigure 2. Spatial Overlap Between Programs and Motor Outcome**
- **eReferences**

### eMethods. Additional Statistical Methods

**Prescott test.** As prespecified, the primary outcome was analyzed with the asymptotic form of the Prescott test with continuity correction[1]. Preferences were arranged in a $3 \times 2$ table of preferred period ($i = 1$, period 1; $i = 2$, no preference; $i = 3$, period 2) by sequence ($j = 1$, clinical → imaging-guided; $j = 2$, imaging-guided → clinical), with cell counts $n_{ij}$ and marginal totals $n_{i.}$, $n_{.j}$, and $n_{..}$. The test statistic is $T = n_{11} - n_{31}$, with expected value $E(T) = n_{.1}(n_{1.} - n_{3.})/n_{..}$ and variance $var(T) = n_{.1} * n_{.2} * ((n_{1.} + n_{3.}) - (n_{1.} - n_{3.})^2 / n_{..}) / (n_{..} * (n_{..} - 1))$. The normal deviate is $Z = (|T - E(T)| - ½) / \sqrt{var(T)}$. This yielded $T = -5$, $E(T) = 0$, $var(T) = 4.76$, $z = 2.06$, and 2-sided $P = .039$. In sensitivity analyses, the asymptotic test without continuity correction yielded $P = .022$, and the exact conditional form of the test, which in the absence of ties is equivalent to the Fisher exact test, yielded 2-sided $P = .057$ (mid-$P = .030$)[2].

**Mixed models.** As prespecified, treatment effects on MDS-UPDRS III[3], FOG-Q[4], and MDS-UPDRS IV after each treatment week were additionally estimated in linear mixed models with treatment, period, and sequence as fixed effects and participant as a random intercept.

**Clinically relevant difference.** For each participant, the difference in MDS-UPDRS III between imaging-guided and clinical stimulation after 1 week was classified as clinically relevant if it reached 3.25 points, the minimal clinically important difference for improvement on the MDS-UPDRS III.[5] The numbers of participants with a relevant advantage for either program were compared with a 2-sided sign test. This analysis was post hoc.

**Domain subscores.** MDS-UPDRS III items were grouped into bradykinesia (items 3.4-3.8 and 3.14), rigidity (3.3), tremor (3.15-3.18), and axial signs (3.1, 3.2, and 3.9-3.13). For each domain, the difference between programs at the acute assessment was compared with the difference at the chronic assessment using paired tests chosen as for the secondary outcomes. This analysis was post hoc.

**Motor diaries.** Participants recorded their motor state in a diary on the first 3 days of the stable phase of each treatment week. For each participant and program, the mean number of hours per state was expressed as a proportion of recorded waking time. ON without troublesome dyskinesia included good mobility, mild dyskinesia, and mild hypokinesia; OFF included troublesome hypokinesia and severe hypokinesia. Participants without evaluable diary days in both weeks were excluded ($n = 2$).

**Subgroup analyses.** As prespecified, we examined the treatment effect by disease type (akinetic-rigid vs tremor-dominant; Mann-Whitney test) and in relation to age, disease duration, levodopa equivalent daily dose, and Montreal Cognitive Assessment score (Spearman correlation). Continuous variables were not dichotomized. Participants with mixed disease type ($n = 2$) were not included in the disease-type comparison. Montreal Cognitive Assessment scores were available for 17 participants. For the 13 participants enrolled before the protocol amendment of January 30, 2025, they were taken from routine clinical care.

**Spatial overlap between programs.** For each hemisphere, the volumes of tissue activated by the clinical and the imaging-guided program were modeled at 2 mA, and their overlap was quantified with the Dice coefficient. As an outcome, a contralateral hemibody score was calculated as the sum of the 11 lateralized MDS-UPDRS III items of the body side contralateral to the hemisphere. Hemispheres were divided at the median Dice coefficient. The difference between programs was analyzed in a linear mixed model with overlap group, time (acute vs chronic), and their interaction as fixed effects and random intercepts for participant and hemisphere. In addition, the change in the between-program difference from the acute to the chronic assessment was regressed on the Dice coefficient as a continuous variable with a random intercept for participant. The median split was chosen post hoc.

**Further exploratory analyses.** In addition to the analyses reported, we explored differences in current-weighted stimulation level and stimulation direction between programs as alternative measures of dissimilarity, the similarity of each study program to the pretrial stimulation setting, associations between treatment effects on different outcomes, and overlap at the participant level. These analyses were consistent with the reported findings and are not shown. No exploratory analysis was adjusted for multiplicity.

#### eTable 1. Mixed Models Including Period and Sequence

| Outcome | Treatment effect (95% CI) | P value | Period effect, P value | Sequence effect, P value |
| --- | --- | --- | --- | --- |
| MDS-UPDRS III | −6.56 (−9.65 to −3.46) | **<.001*** | −0.89, .56 | 5.89, .22 |
| FOG-Q | −2.50 (−3.78 to −1.22) | **<.001*** | −0.39, .54 | 4.50, **.03*** |
| MDS-UPDRS IV | −1.89 (−3.36 to −0.42) | **.01*** | −0.11, .88 | 1.00, .47 |

CI = confidence interval, Treatment effect: imaging-guided minus clinical contact selection after 1 week. Period effect: second vs first treatment week. Sequence effect: clinical first vs imaging-guided first.

#### eTable 2. Secondary Outcomes at Follow-up

| Outcome | Baseline | Follow-up | Mean Difference (95% CI) | P Value |
| --- | --- | --- | --- | --- |
| **MDS-UPDRS, mean (SD)** | | | | |
| Part IA | 1.9 (2.1) | 2.3 (2.2) | +0.4 (−0.4 to 1.3) | .27 |
| Part IB | 6.3 (3.2) | 4.6 (2.8) | −1.7 (−3.0 to −0.3) | **.02*** |
| Part II | 8.1 (3.3) | 7.1 (4.8) | −0.9 (−2.8 to 0.9) | .31 |
| Part IV | 3.4 (3.8) | 2.1 (2.7) | −1.3 (−3.2 to 0.7) | .19 |
| **Patient-reported Outcomes, mean (SD)** | | | | |
| PDQ-39[6] | 16.5 (13.0) | 13.9 (12.5) | −2.6 (−8.9 to 3.6) | .46 |
| FOG-Q | 4.3 (4.7) | 3.6 (4.6) | −0.7 (−2.4 to 0.9) | .36 |
| MDS-NMSS[7] | 40.5 (31.3) | 37.7 (29.1) | −2.8 (−13.4 to 7.7) | .58 |
| **Medication** | | | | |
| LEDD[8], mg/d | 395 (237) | 395 (232) | 0.0 (−17.1 to 17.1) | 1.0 |
| **Program at Follow-up — No. (%)** | | | | |
| Preferred study program | - | 10 (56) | - | - |
| Alternative study program | - | 3 (17) | - | - |
| Pre-trial settings | - | 5 (28) | - | - |

CI = confidence interval, SD = standard deviation. 2-sided P values are from paired t-tests or, for non-normally distributed differences (PDQ-39, LEDD), Wilcoxon signed-rank tests.

### eFigure 1. Secondary Outcomes, Motor Diaries, Subgroup Analyses, and Stimulation Amplitudes

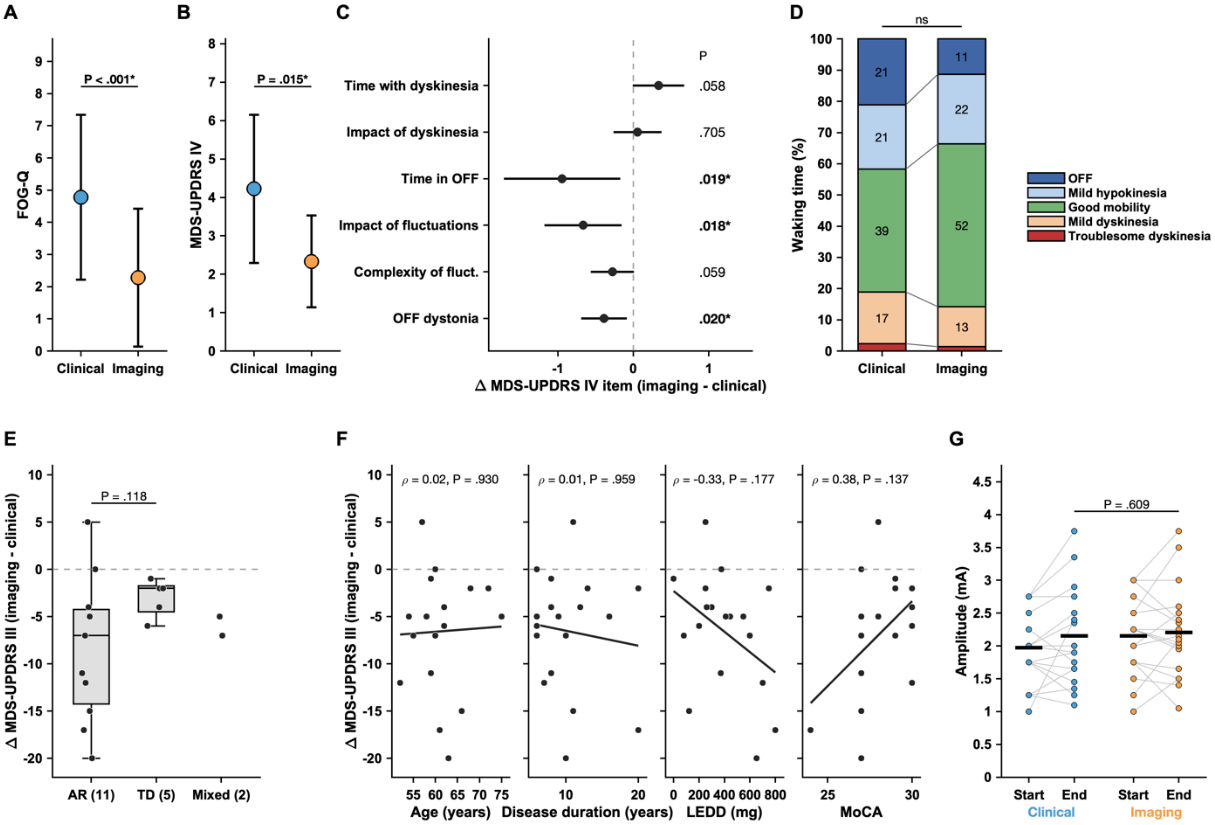



**A and B** FOG-Q and MDS-UPDRS IV after 1 week with each program (mean, 95% CI). **C** Mean difference (imaging - clinical) in MDS-UPDRS IV items (95% CI; P values not adjusted). **D** Motor diary states as proportion of recorded waking time, averaged across participants (n = 16); ns, not significant. **E** Treatment effect on chronic MDS-UPDRS III (imaging - clinical) by disease type (AR, akinetic-rigid; TD, tremor-dominant). **F** Treatment effect in relation to age, disease duration, levodopa equivalent daily dose (LEDD), and Montreal Cognitive Assessment score (MoCA; n = 17) with Spearman correlation. **G** Mean stimulation amplitude at the start and at the end of each treatment week.

### eFigure 2. Spatial Overlap Between Programs and Motor Outcome

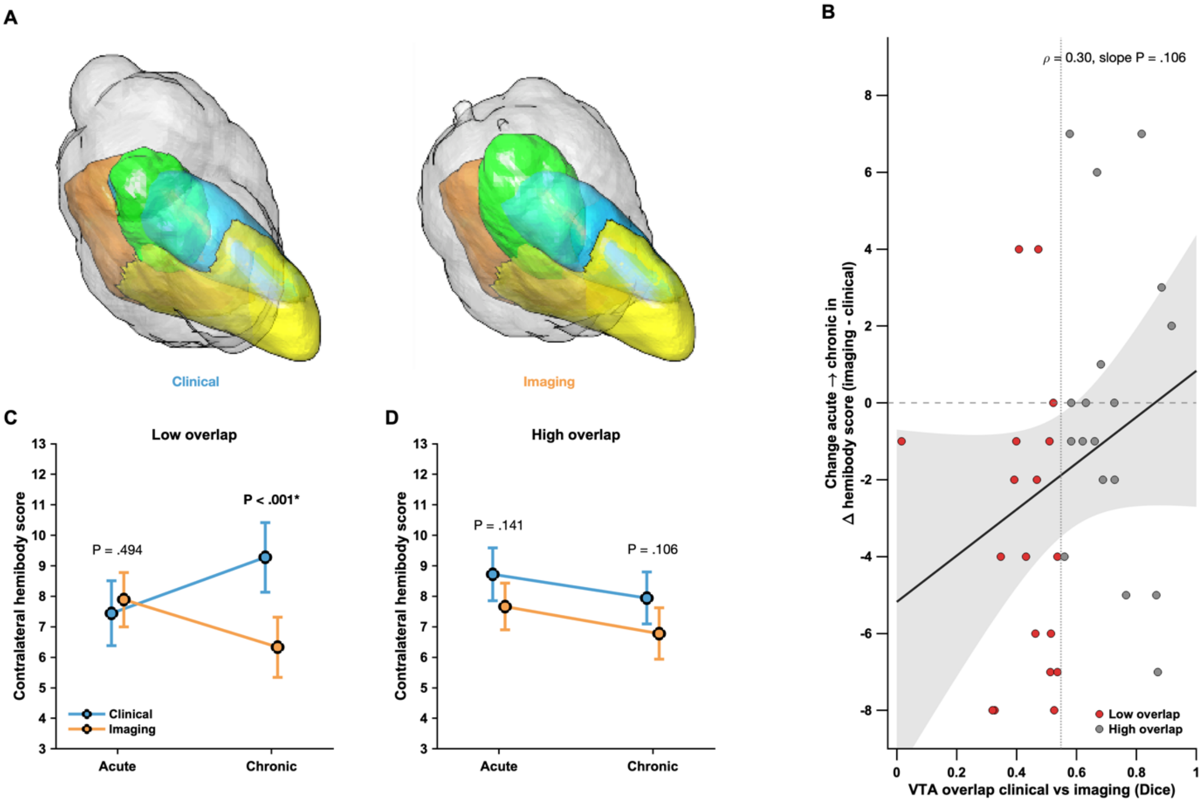


**A** Volumes of tissue activated for clinical and imaging-guided contact selection (2 mA, 60 µs, 130 Hz), transferred into common space and superimposed (36 per condition). Green: region covered by more than 50% of volume. Gray: region covered by at least 1 volume. **B** Change in the between-program difference (imaging-guided minus clinical) from the acute to the chronic assessment in relation to the spatial overlap between both programs (Dice coefficient). Points: hemispheres, colored by overlap group. Dotted line: median used to divide hemispheres into low and high overlap. Line and band: linear mixed model with 95% CI (slope, $P = .11$). **C and D** Contralateral hemibody score with clinical and imaging-guided stimulation at the acute and chronic assessment in hemispheres with low (C) and high (D) overlap (mean and SEM; P values for imaging-guided vs clinical at each time point; overlap-by-time interaction, $P = .009$). All analyses post hoc; $n = 36$ hemispheres with participant as random effect.
